# Artificial intelligence knowledge, readiness, and clinical use among lung transplant clinicians: A pre–post educational intervention study

**DOI:** 10.64898/2026.12.11.26370227

**Authors:** Mrinalini Venkata Subramani, Nicholas Velasquez, Jake Lavko, Elizabeth Leinenweber

## Abstract

Lung transplant (LTx) clinicians’ preparedness to use artificial intelligence (AI) remains understudied. This exploratory single-center study assessed AI use, knowledge, confidence, safety awareness, and institutional policy familiarity. Physicians and advanced practice providers completed anonymous, unlinked surveys before and after a brief educational intervention. Of 24 eligible clinicians, 18 (75.0%) responded at baseline and 14 (58.3%) postintervention. At baseline, 72.2% used AI professionally at least weekly, and half reported no formal training. Self-rated AI knowledge was higher in the postintervention group (Hedges’ *g* = 0.89, *P* = .017). Objective knowledge and safety awareness showed no clear between-group differences. Institutional policy and guidance scores showed the largest between-group difference (Hedges’ *g* = 1.41, *P* < .001). Understanding of tool approval requirements was reported by 92.9% of postintervention respondents and 44.4% at baseline. Only 50.0% of postintervention respondents reported clarity about AI-generated clinical documentation. Unlinked surveys limited assessment of individual change. Frequent AI use alongside gaps in training and guidance underscores the need for foundational AI education and clear institutional governance. Future studies should incorporate patient perspectives and evaluate how AI education and governance shape clinical decisions, patient outcomes, and equity in LTx.

## Introduction

Artificial intelligence (AI), including generative AI and large language models (LLMs), is being explored across health systems for diagnostic support, clinical decision-making, predictive analytics, and care coordination.^1,2^ These tools may streamline workflows, reduce administrative burden, and support more personalized care. Realizing these benefits depends on ease of integration into clinical workflows and reliable performance in new settings or patient populations. Differences between the data used to develop a model and those encountered in practice, known as domain shifts, can affect model performance.^2^ Implementation also requires attention to patient safety, data privacy, algorithmic bias, model transparency, and the risk of overreliance on AI-generated recommendations.^1,2^ Evidence on how these tools perform in clinical practice remains limited. In a systematic review of 519 studies evaluating LLMs in health care, 95.4% assessed accuracy, while only 5% used real patient care data and 4.6% examined deployment considerations.^3^ As clinicians begin using these tools in routine care, their knowledge of AI’s limitations and confidence in evaluating its outputs are important to responsible adoption.^2^

In lung transplantation (LTx), researchers have explored AI across the care pathway, from waitlist management and organ allocation through long-term follow-up. Reviews describe applications in donor matching, ex vivo lung perfusion, diagnostic imaging, and prediction of allograft rejection, survival, and quality of life.^4–6^ Emerging research may use AI to integrate genomic, proteomic, and transcriptomic data to clarify mechanisms of rejection and characterize individual responses to immunosuppression.^5^

Integrating these applications into LTx practice requires sociotechnical readiness at both the institutional and clinician levels.^6^ Programs need infrastructure that supports AI use and protects patient privacy. Clinicians need to judge when AI outputs can inform care and retain responsibility for clinical decisions. A targeted PubMed search on August 22, 2026, identified no directly applicable studies examining AI knowledge, confidence, attitudes, educational needs, institutional policy awareness, or readiness among LTx clinicians. This gap was relevant to our program, where clinicians varied in AI use and readiness and were uncertain about which platforms were approved and which uses were appropriate.

We conducted an exploratory survey-based study among physicians and advanced practice providers (APPs) in a high-volume academic LTx program. We examined how prepared clinicians felt to use AI and how anonymous survey responses differed before and after a brief educational intervention on responsible AI use. The surveys assessed self-reported AI knowledge, current use, confidence, perceived benefits and risks, and institutional policy awareness. We sought to identify educational needs and inform guidance for safe, ethical, and equitable AI use in LTx practice. The study provides a starting point for research across LTx programs on how AI governance at institutional, state, and federal levels shapes clinician use, equity in care, and patient outcomes.

## Methods

### Study design and participants

This exploratory, single-center study used anonymous, unlinked surveys administered before and after an educational intervention in a high-volume academic LTx program. Eligible clinicians were LTx pulmonologists, nurse practitioners, and physician assistants practicing in inpatient or outpatient settings. Northwestern University’s Institutional Review Board determined the study exempt (STU00225855).

### Survey administration and educational intervention

Survey collection occurred over approximately four weeks, from late July through late August 2026. Approximately two weeks after distributing the baseline survey, the research team distributed the educational presentation and opened the postintervention survey. Surveys were administered through REDCap, with invitations and access links distributed through email, QR codes, and Microsoft Teams.

The research team developed a brief PowerPoint presentation covering generative AI fundamentals, clinical applications, limitations, safety, bias, responsible use, and institutional guidance. The narrated presentation was distributed through email and Microsoft Teams for asynchronous viewing and remained available during the postintervention survey period.

Clinicians were encouraged to view the presentation before completing the postintervention survey, but viewing was not required for survey participation. The postintervention survey repeated core baseline measures and assessed reported educational participation, perceived educational impact, and intended practice change. Postintervention responses therefore reflected respondents with potentially differing exposure to the educational material.

### Survey measures

The surveys assessed objective and self-rated knowledge, current AI use, confidence and intended use, risk and safety awareness, perceived benefits, and institutional policy awareness and guidance.

Three objective knowledge questions assessed how LLMs generate responses, how generative AI models are trained, and multistep reasoning. Total scores ranged from 0 to 3, with higher scores indicating more correct responses. Accuracy was summarized for each question. Self-rated knowledge was assessed using a single five-point item ranging from very poor to excellent.

Four domains were assessed using five-point Likert items. Confidence and intended use comprised four items addressing appropriate clinical use, recognition of inaccurate information, workflow suitability, and future use. Risk and safety awareness comprised seven items addressing concerns including hallucinations, bias, overreliance, inequities, and environmental implications. Perceived benefits comprised three items, including access to relevant clinical information and reduced administrative workload. Institutional policy and guidance comprised four items addressing policy familiarity, tool approval, documentation, and sufficiency of available guidance.

Composite scores were calculated as the mean of responses to items within each domain. Objective knowledge scores and self-rated knowledge were analyzed separately to distinguish demonstrated knowledge from participants’ perceptions of their knowledge. The baseline and postintervention questionnaires appear in Appendix A.

### Data management and statistical analysis

Data were managed in REDCap and Microsoft Excel and analyzed in Excel. Surveys with fewer than 80% of applicable items completed were excluded. For retained surveys, Likert composite scores were calculated using available item responses, without imputation. Item-level percentages used the number of respondents answering the item as the denominator.

Descriptive statistics included frequencies, percentages, and objective knowledge-item accuracy. For selected Likert items, agree and strongly agree responses were combined, as were disagree and strongly disagree responses. Differences between baseline and postintervention proportions were reported as percentage-point differences.

Original five-point scores were retained and treated as continuous for exploratory comparisons using Welch’s *t* tests, with 95% confidence intervals and Hedges’ *g* effect sizes. Mann–Whitney *U* tests served as sensitivity analyses. Internal consistency was assessed using the Kuder–Richardson Formula 20 for objective knowledge and Cronbach’s alpha for multi-item Likert composites.

Comparisons involved unlinked respondent groups, and no paired analyses were performed. Some clinicians may have completed both surveys, but within-person dependence could not be assessed because responses were anonymous and unlinked. Tests were two-sided, with a nominal significance threshold of *p* < .05 and no adjustment for multiple comparisons. Findings were interpreted as exploratory.

## Results

### Participation and respondent characteristics

Of 24 eligible clinicians, 18 (75.0%) completed the baseline survey and 14 (58.3%) completed the postintervention survey. Baseline respondents included eight physicians, seven physician assistants, and three nurse practitioners. Half reported no formal AI training (Appendix B, Table B1). Postintervention respondents included six physicians (42.9%) and eight advanced practice providers (57.1%). Thirteen (92.9%) reported completing the educational component.

### AI use and knowledge

Weekly or daily professional AI use was reported by 72.2% of baseline respondents and 50.0% of postintervention respondents. Medical knowledge or topic review was the most common use in both groups, followed by clinical reasoning support. Half of each group reported using AI for research or literature synthesis. OpenEvidence was the most frequently reported platform postintervention (78.6%), followed by ChatGPT (35.7%). The full breakdown of use frequency, purposes, and platforms is presented in Appendix C, Table C1.

Appendix D, Table D1, summarizes outcome comparisons, internal consistency estimates (KR-20 and Cronbach’s α), and sensitivity analyses. Objective knowledge scores showed no clear difference between groups (mean difference, 0.28 [95% CI, −0.46 to 1.02], Hedges’ *g* = 0.26, *P* = .451). Accuracy for each of the three knowledge questions is presented in Appendix D, Table D2. Self-rated knowledge was higher among postintervention respondents (mean difference, 0.67 [95% CI, 0.13 to 1.21], Hedges’ *g* = 0.89, *P* = .017). Half of postintervention respondents rated their knowledge as good or excellent, compared with 11.1% at baseline (Appendix D, Table D3).

### Confidence, intended use, and perceptions of risks and benefits

Confidence and intended-use scores were higher among postintervention respondents in the primary analysis (mean difference, 0.41 [95% CI, 0.02 to 0.79], Hedges’ *g* = 0.72, *P* = .038), with less conclusive results in the sensitivity analysis (*P* = .052). Cronbach’s α for this composite was .84 at baseline and .58 postintervention. Confidence in using AI appropriately in clinical practice was reported by 33.3% at baseline and 57.1% postintervention. Confidence in recognizing inaccurate or misleading information was reported by 50.0% and 71.4%, respectively. Understanding when AI was appropriate within clinical workflows and intending to use it within 12 months were each endorsed by 61.1% at baseline and 85.7% postintervention (Appendix D, Table D4).

Risk and safety awareness scores showed no clear between-group difference (mean difference, 0.04 [95% CI, −0.42 to 0.50], Hedges’ *g* = 0.06, *P* = .860). Perceived-benefit scores also showed no clear difference (mean difference, 0.26 [95% CI, −0.20 to 0.72], Hedges’ *g* = 0.41, *P* = .258) (Appendix D, Table D1). All 14 postintervention respondents agreed that clinicians could become overly reliant on AI, compared with 15 of 18 baseline respondents (Appendix D, Table D5). Improved access to relevant clinical information was the most commonly endorsed benefit in both groups (88.9% at baseline and 92.9% postintervention, Appendix D, Table D6).

### Institutional policy, guidance, and educational feedback

Institutional policy and guidance scores showed the largest between-group difference (mean difference, 0.98 [95% CI, 0.46 to 1.50], Hedges’ *g* = 1.41, *P* < .001). The sensitivity analysis also yielded *P* < .001 (Appendix D, Table D1). Policy familiarity was reported by 22.2% of baseline respondents and 71.4% of postintervention respondents. Among postintervention respondents, 13 of 14 (92.9%) reported understanding approval requirements, seven (50.0%) reported clarity about AI-generated clinical documentation, and eight (57.1%) considered institutional guidance sufficient (Appendix D, Table D7).

Ten postintervention respondents (71.4%) reported greater confidence identifying appropriate AI uses and limitations after the session, and six (42.9%) indicated they were likely to change how they evaluated or used AI. Exploratory subgroup analyses showed no statistically significant differences in the outcomes (all *P* ≥ .305).

## Discussion

### Principle Findings

In this single-center study, we characterized AI use among LTx clinicians and compared their knowledge, confidence, and understanding of institutional guidance before and after a brief educational session was offered. Of 24 eligible clinicians, 18 (75.0%) responded at baseline and 14 (58.3%) postintervention. At baseline, 72.2% reported using AI professionally at least weekly.

Self-rated AI knowledge was higher among postintervention respondents (Hedges’ *g* = 0.89). Scores on the three-item objective assessment showed no clear between-group difference. Confidence and intended-use scores were also higher among postintervention respondents (Hedges’ *g* = 0.72), with less conclusive results in the sensitivity analysis. Confidence in recognizing inaccurate or misleading AI output was reported by 50.0% of baseline respondents and 71.4% of postintervention respondents. Perceived benefits and safety awareness were high at baseline and showed little difference between groups.

Institutional policy and guidance scores showed the largest standardized difference (Hedges’ *g* = 1.41). Familiarity with institutional AI policy was reported by 22.2% of baseline respondents and 71.4% of postintervention respondents. Only half of postintervention respondents reported clarity about when and how to use AI-generated content in clinical documentation.

### Clinical use and Perceived Benefits

In our cohort, 72.2% of baseline respondents reported using AI weekly or daily, most commonly for medical knowledge review (83.3%), clinical reasoning support (72.2%), and literature synthesis (50.0%). This use was common in a group in which half reported no formal AI training and fewer than one-quarter were familiar with institutional AI policy. In LTx, where clinicians must interpret evolving evidence in the context of complex cases, these uses illustrate why clinicians may find AI helpful in daily practice. Perceived-benefit scores were high at baseline and showed no clear difference between survey groups. The survey captured clinicians’ perceptions of usefulness. Effects on workflow efficiency, decision-making accuracy, and patient outcomes were outside the scope of this study.

### Self-efficacy, Clinical Readiness, and Safe AI Use

Half of postintervention respondents rated their AI knowledge as good or excellent, compared with 2 of 18 baseline respondents. Scores on the three-item objective assessment showed no clear difference. Confidence and intended-use scores were higher in the primary analysis, although the sensitivity analysis was less conclusive (*P* = .052). Understanding where AI fit into clinical workflows and intending to use it within 12 months were each endorsed by 85.7% of postintervention respondents, compared with 61.1% at baseline. On a separate item, six of 14 postintervention respondents said they were likely to change how they evaluated or used AI. These findings raise the question of what helps clinicians translate confidence and intention into practice.

The socioecological model helps explain how influences at several levels shape clinicians’ decisions about AI use.^7^ At the individual level, age, prior training, and confidence in evaluating outputs may influence readiness. Team norms and supervisors’ practices may shape whether clinicians feel comfortable discussing AI use. A clinician who uses AI to review evidence may hesitate to disclose that use if colleagues might question their expertise. Such concerns may reflect whether clinicians view AI as supporting skills central to their professional role.^8^ Broader professional norms about independent judgment and exposure to reports of AI-related harm or misinformation may also shape which uses clinicians consider acceptable. Institutional policies determine which tools clinicians can access, what information they can enter, and which uses are permitted.

A scoping review of 46 articles identified expected improvements in clinical work and access to training and technical support as common factors in AI acceptance.^9^ Support from colleagues and leaders could encourage use, while poor design and limited interoperability could hinder integration into routine care.^9^ At Northwestern Medicine (NM), postintervention respondents most often reported using OpenEvidence (78.6%) and ChatGPT (35.7%). Fewer reported using NM Chat (28.6%) or Microsoft Copilot (21.4%). However, institutional policy identifies NM Chat and the internal version of Microsoft Copilot as the approved tools.^10^ Future studies could examine whether response speed, output quality, ease of use, and fit with LTx workflows help explain clinicians’ platform choices.

Respondents commonly used AI to support clinical reasoning. At baseline, 72.2% used AI professionally at least weekly, and half reported no formal training. Confidence in recognizing inaccurate or misleading outputs was reported by 50.0% of baseline respondents and 71.4% of postintervention respondents. All 14 postintervention respondents acknowledged the risk of overreliance.

A national survey of Veterans Health Administration primary care clinicians found a similar training gap.^11^ Roughly two-thirds used AI, nearly 9 in 10 rated training a moderate or high priority, and only 26.5% had received any training.^11^ Just over one-third felt confident describing sources of AI bias, and fewer than half felt they understood the ethical issues involved.^11^ Addressing this gap requires understanding what existing programs teach and how well they prepare clinicians to use AI in practice. A systematic review of 27 studies found that two-thirds of AI training programs for healthcare workers introduced AI fundamentals, and only about one-third covered safe clinical use and critical appraisal.^12^ Studies reported gains in knowledge and skills, but few assessed whether learners applied those skills at work, and none evaluated changes in organizational practice or patient outcomes.^12^

Foundational AI literacy should begin early in allied health and medical school curricula. Learners should practice writing prompts, verifying outputs against trusted sources, and identifying appropriate uses in coursework and research. Clinical cases can illustrate how errors and bias affect patient outcomes and equity. Health systems could reinforce these skills through ongoing, role-specific education and assessment as tools, policies, and workflows evolve. In LTx, team-based workshops could use examples of misleading outputs to help clinicians decide when to revise a prompt, verify an answer independently, or set the tool aside.^6^

### Multilevel AI Governance, Policy, and Ethics in Health Care: Implications for Lung Transplant Practice

AI governance in health care spans international ethics guidance, federal and state regulation, and institutional policies. These safeguards vary in scope and specificity, from broad principles for protecting patient autonomy and privacy to rules about which tools clinicians may use and how they should verify AI-generated content.

#### International, Federal, and State Approaches

The World Health Organization’s 2024–2025 survey of 50 Member States in its European Region illustrates how adoption can outpace formal safeguards. Nearly two-thirds reported using or piloting AI-assisted diagnostics, and half reported using or piloting chatbots to assist patients.^13^ Only 4 of the 50 countries had published a dedicated national AI strategy for health.^13^ Just 28% had issued AI ethics guidelines for health or across sectors, and only four countries had issued guidelines specific to health care.^13^ Nearly 4 in 10 reported having no AI ethics guidelines, and 3 in 5 had issued no practical guidance for assessing legal and ethical risks to patients and the public.^14^

In the United States, the Food and Drug Administration (FDA) reviews medical devices, including AI-enabled diagnostic devices. Systems that continue to learn after deployment pose a regulatory challenge because their performance may change after initial review.^15^ State legislatures have addressed a broader range of uses, from health plan utilization review to clinical care. By November 2025, more than 250 state bills related to AI in health care had been introduced, and a small fraction had been enacted. State requirements vary by jurisdiction and clinical use.^16^ For example, Illinois House Bill 1806 limits AI use in therapy and psychotherapy by prohibiting independent therapeutic decisions while permitting certain administrative uses.^16^ Texas Senate Bill 1188 requires practitioners who use AI for specified diagnostic purposes to disclose that use to patients and review records created with AI.^16^

The National Academies of Sciences, Engineering, and Medicine (NASEM) recommends matching oversight to the risk of each use and sharing policy templates, legal and technical expertise, and evaluation standards.^17^ Transplant societies and health systems could develop shared resources to help programs with different staffing and technical capacity apply consistent safeguards.

#### Institutional Policy and Guidance at Northwestern Medicine

Northwestern Medicine’s June 2026 AI policy requires institutional review and approval of external AI tools and identifies NM Chat and internal Microsoft Copilot as approved generative AI tools.^10^ The policy permits entry of the minimum necessary protected health information into NM Chat.^10^ It does not specify the approval status or permitted uses of platforms such as OpenEvidence, public ChatGPT, and Claude. For example, clinicians consulting the policy may still be unsure whether they can use an external tool to locate published evidence when their query contains no patient information. For clinical documentation, the policy requires approval from Corporate Compliance, the Office of General Counsel, and Information Services before clinicians incorporate AI output into a note.^10^ Clinicians must independently validate the content before entering it into the patient record.^10^

Among postintervention respondents, 13 of 14 reported understanding institutional approval requirements, while only seven reported clarity about AI-generated clinical documentation. This gap suggests that clinicians may understand the approval process and still have questions about how it applies to routine tasks. Guidance for lung transplant teams could distinguish searching for published evidence, summarizing patient-specific information, and drafting a clinical note. For each task, it could specify which platforms are authorized, what information clinicians may enter, and what they should verify before using the output.

#### Clinical Accountability and Organizational Readiness

When AI informs care, preserving patient autonomy includes explaining its role in terms patients can understand.^15^ Accountability extends across the workflow. Developers can communicate intended uses and limitations, health systems can define and monitor permitted uses, and clinicians can verify the information they rely on.^1^ In LTx, the level of verification depends on the decision. An AI-generated summary may help locate evidence, while applying that evidence to an individual patient may require checking primary sources or conducting an independent literature review.

A summit report published in the *Journal of the American Medical Association* (*JAMA*) emphasizes that evaluation should examine where AI enters a workflow, how it changes clinicians’ decisions or actions, and whether changes in care or patient outcomes can be attributed to its use.^1^ NASEM also highlights how AI can reshape individual tasks and the skills they require.^18^ Together, these considerations suggest that evaluating a tool in transplant practice involves assessing both the quality of its output and how clinicians interpret, verify, and act on that output in their own workflows.

Organizational readiness includes the capacity to implement and sustain AI use over time.^17^ Before adoption, transplant programs could assess workforce skills, workflow fit, data security, and resources for training, maintenance, and oversight. Leaders can involve frontline clinicians in selecting and piloting tools and provide time for ongoing education. After deployment, an oversight team could monitor each use in proportion to its risk, review staff reports of errors or safety concerns and clarify guidance or pause a use when warranted.

### Limitations and Generalizability

The small, single-center sample limited statistical power and generalizability. Survey responses were susceptible to selection, nonresponse, and social desirability bias. Because responses were anonymous and unlinked, comparisons reflect aggregate differences between survey groups. The absence of a control group precludes attributing those differences to the educational intervention. Although the findings reflect one program’s experience, the educational and policy needs identified may be relevant to other LTx programs, particularly high-volume centers with similar clinical workflows.

### Future Directions

Responsible AI adoption in LTx requires critical appraisal of AI outputs and independent clinical judgment.^18,19^ Involving patients, patient organizations, clinicians, and researchers in AI design and evaluation can help align AI use with clinical needs and patient and public priorities while preserving clinician accountability.^18^

Evidence on LTx patients’ views of AI use by their care teams remains limited. In a survey of 218 solid organ transplant recipients, including 34 lung recipients, self-rated AI knowledge averaged 2.4/10 overall.^20^ LTx recipients rated their knowledge of AI applications in transplantation at 0.4/10.^20^ Overall views were moderately positive (5.8/10).^20^ Respondents saw potential for AI to improve immunosuppressant monitoring and help predict rejection and other complications.^20^ Concerns included errors and loss of human contact in care.^20^

Linked longitudinal studies across centers should assess how AI use relates to workload, team dynamics, clinical decisions, and patient safety. Interviews with clinicians and institutional leaders could clarify tool preferences, approval decisions, and gaps in guidance. Future studies could also use legal epidemiology methods to examine how AI laws, regulations, and institutional policies shape clinical use and transplant outcomes, including whether benefits and risks vary across patient groups.^21^ Patient input could clarify which uses are acceptable and what patients expect regarding disclosure and clinician oversight.^19^ Evaluations should also assess what patients know about AI and how they use it to manage their care.^22^

## Conclusion

This single-center study examined AI use and clinician preparedness before and after a brief educational intervention in LTx. Most baseline respondents used AI at least weekly, yet few were familiar with institutional policy. Institutional policy and guidance scores were significantly higher among postintervention respondents, although only half reported clarity about AI-generated documentation. Other transplant programs can use these findings to assess local education and policy needs, including accountability, bias, and patient privacy. Further research should evaluate whether AI reduces administrative burden, supports research and clinical decisions, and improves patient outcomes and equity in transplant care.

## Acknowledgments and Funding

The authors thank Mary Carns (Manager of Clinical Research Programs, Northwestern University) for administrative assistance with REDCap and the lung transplant clinicians at Northwestern Medicine’s Canning Thoracic Institute for participating in the study. This study received no external funding.

## Data Availability Statement

Aggregate survey results are available in the appendix tables in the Supporting Information. Individual survey responses will not be shared to protect participant confidentiality.

## Declaration of Generative AI Use

During the preparation of this manuscript, the authors used ChatGPT (OpenAI) to improve readability and language, check abbreviations for consistency, and assist with table formatting. The authors also used ChatGPT to assist with writing and troubleshooting code for analyses performed in Microsoft Excel. Following use of the tool, the authors reviewed and edited the manuscript as necessary and accept full responsibility for its content.

## Supporting Information Statement

Appendices A–D are provided in the accompanying supplementary file.

