## Supplemental Files for "Artificial intelligence knowledge, readiness, and clinical use among lung transplant clinicians: A pre–post educational intervention study"

#### Appendix A. Baseline and Postintervention Questionnaires

#### Preintervention Survey

##### Section 1. Demographics

1. What is your age in years?
☐ 18–24
☐ 25–34
☐ 35–44
☐ 45–54
☐ 55–64
☐ 65+
☐ Prefer not to say

2. How do you describe your gender identity?
☐ Woman
☐ Man
☐ Non-binary / gender diverse
☐ Prefer to self-describe: _______
☐ Prefer not to say

3. How do you describe your race and/or ethnicity? *Select all that apply.*
☐ White
☐ Black or African American
☐ Hispanic or Latino/a/x
☐ Asian
☐ Native Hawaiian or Other Pacific Islander
☐ American Indian or Alaska Native
☐ Middle Eastern or North African
☐ Another race/ethnicity: _______
☐ Prefer not to say

4. What is your primary clinical role?
☐ Nurse Practitioner
☐ Physician Assistant
☐ Physician

5. Which lung transplant setting(s) do you primarily practice in? *Select all that apply.*
☐ Inpatient lung transplant service
☐ Outpatient lung transplant clinic
☐ Medical ICU (lung transplant patients)

6. How many years have you worked in lung transplantation?
☐ Less than 1 year
☐ 1–5 years
☐ 6–10 years
☐ 11 or more years

7. How many years of clinical experience do you have?
☐ 1–5 years
☐ 6–10 years
☐ 11–20 years
☐ More than 20 years

8. Have you received any formal education or training related to AI in healthcare?
☐ No formal training
☐ Informal self-learning (articles, podcasts, online resources)
☐ Continuing education or workshops
☐ Graduate or professional coursework
☐ Other (please specify): _______

#### Section 2. Objective Knowledge Questions

1. Large language models (e.g., ChatGPT, Gemini, Claude, Microsoft Copilot) primarily generate responses by:
☐ Applying fixed clinical rules
☐ Searching a live medical database
☐ Predicting the most likely next word or token based on patterns learned during training
☐ Reasoning like a human clinician
☐ Don’t know

2. Which statement best describes how generative AI models are trained?
☐ Exclusively on peer-reviewed medical literature
☐ On curated hospital electronic health records
☐ On large, diverse datasets that may include biased or incomplete information
☐ Only on expert-verified sources
☐ Don’t know

3. Some newer AI models are designed to perform multi-step “reasoning,” which generally:

☐ Eliminates bias entirely
☐ Requires more computational resources and cost
☐ Guarantees clinical accuracy
☐ Removes the need for human oversight
☐ Don’t know

#### Section 3. Team Assessment and Descriptive Questions

1. How often do you currently use AI tools in your professional work?

☐ Never
☐ Less than once a month
☐ Monthly
☐ Weekly
☐ Daily

2. For which of the following purposes do you use AI tools? *Select all that apply.*

☐ General medical knowledge or topic review
☐ Clinical reasoning support (diagnosis or treatment considerations)
☐ Documentation (notes, summaries, discharge instructions)
☐ Insurance-related tasks (prior authorizations, appeals)
☐ Research or literature synthesis
☐ Data analysis
☐ Administrative tasks
☐ I do not currently use AI tools

3. How would you rate your overall knowledge of generative AI?

☐ Very poor
☐ Poor
☐ Fair
☐ Good
☐ Excellent

#### Section 4. AI Self-Efficacy and Clinical Readiness

*Response options for each statement:* strongly disagree, disagree, neutral, agree, strongly agree.

1. I feel confident using AI tools appropriately in my clinical practice.
2. I feel confident recognizing when AI-generated information may be inaccurate or misleading.
3. I understand when AI tools are appropriate to use within clinical workflows.
4. I intend to incorporate AI tools into my clinical practice over the next 12 months.

#### Section 5. AI Risk, Safety, and Broader Implications

*Response options for each statement:* strongly disagree, disagree, neutral, agree, strongly agree.

1. AI tools can generate responses that sound plausible but are factually incorrect (“hallucinations”).
2. AI tools may reflect or amplify existing social, racial, or clinical biases present in their training data.
3. There is a risk that clinicians may over-rely on AI recommendations, potentially reducing critical clinical judgment.
4. Frequent reliance on AI tools may negatively impact clinicians’ independent problem-solving and critical thinking skills over time.
5. AI tools may give the impression of understanding or reasoning beyond their actual capabilities.
6. AI has the potential to support more efficient patient care.
7. AI tools may contribute to health inequities if access and implementation differ across healthcare settings.
8. AI has the potential to improve healthcare providers’ access to relevant clinical information.
9. The energy and computational demands of AI systems may have environmental implications that should be considered in healthcare adoption.
10. AI has the potential to reduce administrative burden for healthcare providers.

#### Section 6. Organizational Governance and Clarity

*Response options for each statement:* strongly disagree, disagree, neutral, agree, strongly agree.

1. I am familiar with Northwestern Medicine’s policies or guidance regarding AI use in clinical care.
2. I understand that approval from Information Security, Corporate Compliance, or related oversight offices is required to use certain generative AI tools at Northwestern Medicine.
3. I am clear on when and how AI-generated content may be used in clinical documentation at Northwestern Medicine.
4. I have sufficient institutional guidance to use AI tools safely and appropriately.

*Scoring note.* The objective knowledge questions were scored, and the team assessment and descriptive questions were unscored. Higher Scale 1 scores indicated greater confidence and readiness. Higher Scale 3 scores indicated greater perceived institutional readiness. For analysis, Scale 2 items 1–5, 7, and 9 contributed to the risk and safety awareness score, and items 6, 8, and 10 contributed to the perceived benefits score.

### Postintervention Survey

#### Section 1. Demographics

1. Did you complete the AI educational component?

☐ Yes
☐ No

2. What is your primary clinical role?

☐ Nurse Practitioner
☐ Physician Assistant
☐ Physician

3. Which lung transplant setting(s) do you primarily practice in? *Select all that apply.*

☐ Inpatient lung transplant service
☐ Outpatient lung transplant clinic
☐ Medical ICU (lung transplant patients)

#### Section 2. Team Assessment and Descriptive Questions

1. How often do you currently use AI tools in your professional work?

☐ Never
☐ Less than once a month
☐ Monthly
☐ Weekly
☐ Daily

2. For which of the following purposes do you use AI tools? *Select all that apply.*

☐ General medical knowledge or topic review
☐ Clinical reasoning support (diagnosis or treatment considerations)
☐ Documentation (notes, summaries, discharge instructions)
☐ Insurance-related tasks (prior authorizations, appeals)
☐ Research or literature synthesis
☐ Data analysis
☐ Administrative tasks
☐ I do not currently use AI tools

3. Which of the following AI tools or platforms do you currently use for clinical, research, educational, or administrative tasks? *Select all that apply.*

☐ ChatGPT
☐ Microsoft Copilot
☐ Google Gemini

☐ NM Chat
☐ Claude
☐ OpenEvidence
☐ Perplexity
☐ UpToDate Expert AI
☐ Other AI tool or platform (please specify): _______
☐ I do not currently use AI tools or platforms for these tasks

4. How would you rate your overall knowledge of generative AI?
☐ Very poor
☐ Poor
☐ Fair
☐ Good
☐ Excellent

#### Section 3. Objective Knowledge Questions

1. Large language models (e.g., ChatGPT, Gemini, Claude, Microsoft Copilot) primarily generate responses by:
☐ Applying fixed clinical rules
☐ Searching a live medical database
☐ Predicting the most likely next word or token based on patterns learned during training
☐ Reasoning like a human clinician
☐ Don’t know

2. Which statement best describes how generative AI models are trained?
☐ Exclusively on peer-reviewed medical literature
☐ On curated hospital electronic health records
☐ On large, diverse datasets that may include biased or incomplete information
☐ Only on expert-verified sources
☐ Don’t know

3. Some newer AI models are designed to perform multi-step “reasoning,” which generally:
☐ Eliminates bias entirely
☐ Requires more computational resources and cost
☐ Guarantees clinical accuracy
☐ Removes the need for human oversight
☐ Don’t know

#### Section 4. AI Self-Efficacy and Clinical Readiness

*Response options for each statement:* strongly disagree, disagree, neutral, agree, strongly agree.

1. Confidence in AI Use
   I feel confident using AI tools appropriately in my clinical practice.
2. Ability to Identify Limitations
   I feel confident recognizing when AI-generated information may be inaccurate or misleading.
3. I understand when AI tools are appropriate to use within clinical workflows.
4. I intend to incorporate AI tools into my clinical practice over the next 12 months.

#### Section 5. AI Risk, Safety, and Broader Implications

*Response options for each statement:* strongly disagree, disagree, neutral, agree, strongly agree.

1. AI tools can generate responses that sound plausible but are factually incorrect (“hallucinations”).
2. AI tools may reflect or amplify existing social, racial, or clinical biases present in their training data.
3. There is a risk that clinicians may over-rely on AI recommendations, potentially reducing critical clinical judgment.
4. Frequent reliance on AI tools may negatively impact clinicians’ independent problem-solving and critical thinking skills over time.
5. AI tools may give the impression of understanding or reasoning beyond their actual capabilities.
6. AI has the potential to support more efficient patient care.
7. AI tools may contribute to health inequities if access and implementation differ across healthcare settings.
8. AI has the potential to improve healthcare providers’ access to relevant clinical information.
9. The energy and computational demands of AI systems may have environmental implications that should be considered in healthcare adoption.
10. AI has the potential to reduce administrative burden for healthcare providers.

#### Section 6. Organizational Governance and Clarity

*Response options for each statement:* strongly disagree, disagree, neutral, agree, strongly agree.

1. I am familiar with Northwestern Medicine’s policies or guidance regarding AI use in clinical care.
2. I understand that approval from Information Security, Corporate Compliance, or related oversight offices is required to use certain generative AI tools at Northwestern Medicine.
3. I am clear on when and how AI-generated content may be used in clinical documentation at Northwestern Medicine.
4. I have sufficient institutional guidance to use AI tools safely and appropriately.

#### Reflection Questions

*Response options for each statement:* strongly disagree, disagree, neutral, agree, strongly agree.

1. As a result of the educational session, I feel more confident identifying appropriate use cases and limitations of AI in lung transplant care.
2. I am likely to modify how I evaluate or use AI tools in my clinical practice following this session.

*Scoring note.* The objective knowledge questions were scored, and the team assessment and descriptive questions were unscored. Higher Scale 1 scores indicated greater confidence and readiness. Higher Scale 3 scores indicated greater perceived institutional readiness. For analysis, Scale 2 items 1–5, 7, and 9 contributed to the risk and safety awareness score, and items 6, 8, and 10 contributed to the perceived benefits score.

### Appendix B. Baseline Respondent Characteristics

**Table B1.** Baseline Demographic and Professional Characteristics of Respondents

| Characteristic | Category | n (%) |
| --- | --- | ---: |
| Age, years | 18–24 | 1 (5.6) |
| | 25–34 | 8 (44.4) |
| | 35–44 | 8 (44.4) |
| | 55–64 | 1 (5.6) |
| Gender identity | Woman | 8 (44.4) |
| | Man | 9 (50.0) |
| | Prefer not to say | 1 (5.6) |
| Race and ethnicity[a] | White | 12 (66.7) |
| | Asian | 4 (22.2) |
| | Middle Eastern or North African | 1 (5.6) |
| | Prefer not to say | 2 (11.1) |
| Primary clinical role | Nurse practitioner | 3 (16.7) |
| | Physician assistant | 7 (38.9) |
| | Physician | 8 (44.4) |
| Clinical practice setting[a] | Inpatient lung transplant service | 15 (83.3) |
| | Medical ICU | 10 (55.6) |
| | Outpatient lung transplant clinic | 6 (33.3) |
| Lung transplant experience | Less than 1 year | 3 (16.7) |
| | 1–5 years | 12 (66.7) |
| | 6–10 years | 1 (5.6) |
| | 11 or more years | 2 (11.1) |
| Total clinical experience | 1–5 years | 8 (44.4) |
| | 6–10 years | 3 (16.7) |
| | 11–20 years | 6 (33.3) |
| | More than 20 years | 1 (5.6) |
| Prior AI education or training | No formal training | 9 (50.0) |
| | Informal self-learning | 6 (33.3) |
| | Continuing education or workshops | 2 (11.1) |
| | Graduate or professional coursework | 1 (5.6) |

*Note.* Baseline $n = 18$. Categories with no responses are omitted. [a] Respondents could select multiple categories, so percentages may exceed 100%.

### Appendix C. Professional AI Use

**Table C1.** Frequency and Purposes of Professional AI Use and Platforms Reported by Survey Period

| Characteristic | Baseline (n = 18), n (%) | Postintervention (n = 14), n (%) |
| --- | ---: | ---: |
| **Frequency of professional AI use** | | |
| Never | 2 (11.1) | 2 (14.3) |
| Less than monthly | 2 (11.1) | 1 (7.1) |
| Monthly | 1 (5.6) | 4 (28.6) |
| Weekly | 7 (38.9) | 3 (21.4) |
| Daily | 6 (33.3) | 4 (28.6) |
| **Purposes for using AI**[a] | | |
| Medical knowledge or topic review | 15 (83.3) | 13 (92.9) |
| Clinical reasoning support | 13 (72.2) | 9 (64.3) |
| Research or literature synthesis | 9 (50.0) | 7 (50.0) |
| Administrative tasks | 5 (27.8) | 5 (35.7) |
| Documentation | 4 (22.2) | 5 (35.7) |
| Insurance-related tasks | 3 (16.7) | 4 (28.6) |
| Data analysis | 2 (11.1) | 3 (21.4) |
| Do not currently use AI | 2 (11.1) | 1 (7.1) |
| **AI platforms used**[a,b] | | |
| OpenEvidence | — | 11 (78.6) |
| ChatGPT | — | 5 (35.7) |
| NM Chat | — | 4 (28.6) |
| UpToDate Expert AI | — | 4 (28.6) |
| Microsoft Copilot | — | 3 (21.4) |
| Claude | — | 3 (21.4) |
| Other platform | — | 2 (14.3) |
| Google Gemini | — | 1 (7.1) |
| Perplexity | — | 1 (7.1) |
| Do not currently use an AI platform | — | 1 (7.1) |

*Note.* Data are presented as n (%). The baseline survey included 18 respondents, and the postintervention survey included 14. Responses were anonymous and unlinked, so the table describes differences between respondent groups.

[a] Respondents could select multiple purposes and platforms. Percentages may therefore sum to more than 100%.

[b] Platform use was assessed only on the postintervention survey. A dash indicates that platform use was not assessed at baseline.

### Appendix D. AI Outcomes and Item-Level Survey Responses

**Table D1.** AI Outcomes, Reliability, and Sensitivity Analyses by Survey Period

| Outcome (score range) | Baseline, mean (SD) | Postintervention, mean (SD) | Reliability, baseline / postintervention | Mean difference (95% CI) | Welch $p$ | Hedges’ $g$ | Mann–Whitney $p$ |
| --- | --- | --- | --- | --- | --- | --- | --- |
| Objective AI knowledge (0–3) | 2.22 (1.11) | 2.50 (0.94) | KR-20: .83 / .76 | 0.28 (−0.46 to 1.02) | .451 | 0.26 | .403 |
| Self-rated AI knowledge (1–5) | 2.83 (0.71) | 3.50 (0.76) | NA (single item) | 0.67 (0.13 to 1.21) | .017 | 0.89 | .018 |
| Confidence and intended use (1–5) | 3.49 (0.62) | 3.89 (0.45) | α: .84 / .58 | 0.41 (0.02 to 0.79) | .038 | 0.72 | .052 |
| AI risk and safety awareness (1–5) | 4.10 (0.62) | 4.14 (0.63) | α: .83 / .88 | 0.04 (−0.42 to 0.50) | .860 | 0.06 | .969 |
| Perceived benefits of AI (1–5) | 4.07 (0.58) | 4.33 (0.67) | α: .81 / .89 | 0.26 (−0.20 to 0.72) | .258 | 0.41 | .239 |
| Institutional policy and guidance (1–5) | 2.79 (0.57) | 3.77 (0.79) | α: .66 / .86 | 0.98 (0.46 to 1.50) | <.001 | 1.41 | <.001 |

*Note.* Baseline $n = 18$ and postintervention $n = 14$. Mean differences are postintervention minus baseline. Welch’s independent-samples $t$ tests were the primary exploratory comparisons, and Mann–Whitney $U$ tests were sensitivity analyses. All $p$ values are two-sided and unadjusted for multiple comparisons. Internal consistency was assessed using Kuder–Richardson Formula 20 (KR-20) for the three dichotomously scored objective knowledge items and Cronbach’s alpha (α) for the multi-item Likert composites. CI, confidence interval. NA, not applicable. SD, standard deviation.

**Table D2.** Objective AI Knowledge Assessment by Survey Period

| Knowledge question | Survey period | Correct, n/N (%) | Incorrect, n/N (%) |
| --- | --- | ---: | ---: |
| How large language models generate responses | Baseline | 10/18 (55.6) | 8/18 (44.4) |
| | Postintervention | 11/14 (78.6) | 3/14 (21.4) |
| How generative AI models are trained | Baseline | 15/18 (83.3) | 3/18 (16.7) |
| | Postintervention | 13/14 (92.9) | 1/14 (7.1) |
| Implications of multi-step AI reasoning | Baseline | 15/18 (83.3) | 3/18 (16.7) |
| | Postintervention | 11/14 (78.6) | 3/14 (21.4) |
| All 3 items combined | Baseline | 40/54 (74.1) | 14/54 (25.9) |
| | Postintervention | 35/42 (83.3) | 7/42 (16.7) |

*Note.* Incorrect responses include incorrect answer choices and “don’t know” responses. The combined row counts item responses across all three questions per respondent, yielding 54 baseline and 42 postintervention item responses. Surveys were anonymous and unlinked.

**Table D3.** Self-Rated Generative AI Knowledge by Survey Period

| Rating | Baseline, n (%) | Postintervention, n (%) |
| --- | ---: | ---: |
| Very poor | 1 (5.6) | 0 (0.0) |
| Poor | 3 (16.7) | 1 (7.1) |
| Fair | 12 (66.7) | 6 (42.9) |
| Good | 2 (11.1) | 6 (42.9) |
| Excellent | 0 (0.0) | 1 (7.1) |

*Note.* Baseline $n = 18$ and postintervention $n = 14$. Responses were anonymous and unlinked.

**Table D4.** Confidence and Intended-Use Responses by Survey Period

| Survey item | Survey period | Disagree or strongly disagree, n (%) | Neutral, n (%) | Agree or strongly agree, n (%) |
| --- | --- | --- | --- | --- |
| Confident using AI appropriately in clinical practice | Baseline | 2 (11.1) | 10 (55.6) | 6 (33.3) |
| | Postintervention | 0 (0.0) | 6 (42.9) | 8 (57.1) |
| Confident recognizing inaccurate or misleading AI information | Baseline | 2 (11.1) | 7 (38.9) | 9 (50.0) |
| | Postintervention | 0 (0.0) | 4 (28.6) | 10 (71.4) |
| Understand when AI is appropriate within clinical workflows | Baseline | 2 (11.1) | 5 (27.8) | 11 (61.1) |
| | Postintervention | 0 (0.0) | 2 (14.3) | 12 (85.7) |
| Intend to incorporate AI within 12 months | Baseline | 1 (5.6) | 6 (33.3) | 11 (61.1) |
| | Postintervention | 1 (7.1) | 1 (7.1) | 12 (85.7) |

*Note.* Baseline $n = 18$ and postintervention $n = 14$. Responses were grouped into the three categories shown. Responses were anonymous and unlinked.

**Table D5.** AI Risk and Safety Awareness Responses by Survey Period

| Survey item | Survey period | Disagree or strongly disagree, n (%) | Neutral, n (%) | Agree or strongly agree, n (%) |
| --- | --- | --- | --- | --- |
| AI may generate plausible but factually incorrect information | Baseline | 0 (0.0) | 3 (16.7) | 15 (83.3) |
| | Postintervention | 0 (0.0) | 1 (7.1) | 13 (92.9) |
| AI may reflect or amplify biases in its training data | Baseline | 0 (0.0) | 5 (27.8) | 13 (72.2) |
| | Postintervention | 1 (7.1) | 1 (7.1) | 12 (85.7) |
| Clinicians may over-rely on AI, reducing clinical judgment | Baseline | 1 (5.6) | 2 (11.1) | 15 (83.3) |
| | Postintervention | 0 (0.0) | 0 (0.0) | 14 (100.0) |
| AI reliance may negatively affect independent problem-solving | Baseline | 2 (11.1) | 2 (11.1) | 14 (77.8) |
| | Postintervention | 2 (14.3) | 3 (21.4) | 9 (64.3) |
| AI may appear to understand or reason beyond its capabilities | Baseline | 0 (0.0) | 3 (16.7) | 15 (83.3) |
| | Postintervention | 0 (0.0) | 3 (21.4) | 11 (78.6) |
| AI may contribute to health inequities | Baseline | 1 (5.6) | 5 (27.8) | 12 (66.7) |
| | Postintervention | 1 (7.1) | 3 (21.4) | 10 (71.4) |
| AI’s energy and computational demands may have environmental implications | Baseline | 2 (11.1) | 1 (5.6) | 15 (83.3) |
| | Postintervention | 1 (7.1) | 2 (14.3) | 11 (78.6) |

*Note.* Baseline $n = 18$ and postintervention $n = 14$. Responses were grouped into the three categories shown. Responses were anonymous and unlinked.

**Table D6.** Perceived Benefits of AI Responses by Survey Period

| Survey item | Survey period | Disagree or strongly disagree, n (%) | Neutral, n (%) | Agree or strongly agree, n (%) |
| --- | --- | ---: | ---: | ---: |
| AI may support more efficient patient care | Baseline | 0 (0.0) | 3 (16.7) | 15 (83.3) |
| | Postintervention | 0 (0.0) | 3 (21.4) | 11 (78.6) |
| AI may improve access to relevant clinical information | Baseline | 0 (0.0) | 2 (11.1) | 16 (88.9) |
| | Postintervention | 0 (0.0) | 1 (7.1) | 13 (92.9) |
| AI may reduce administrative burden | Baseline | 0 (0.0) | 5 (27.8) | 13 (72.2) |
| | Postintervention | 0 (0.0) | 2 (14.3) | 12 (85.7) |

*Note.* Baseline $n = 18$ and postintervention $n = 14$. Responses were grouped into the three categories shown. Responses were anonymous and unlinked.

**Table D7.** Institutional AI Policy and Guidance Responses by Survey Period

| Survey item | Survey period | Disagree or strongly disagree, n (%) | Neutral, n (%) | Agree or strongly agree, n (%) |
| --- | --- | ---: | ---: | ---: |
| Familiar with Northwestern Medicine policies or guidance regarding AI use in clinical care | Baseline | 10 (55.6) | 4 (22.2) | 4 (22.2) |
| | Postintervention | 1 (7.1) | 3 (21.4) | 10 (71.4) |
| Understand approval requirements for implementing certain AI tools at Northwestern Medicine | Baseline | 2 (11.1) | 8 (44.4) | 8 (44.4) |
| | Postintervention | 0 (0.0) | 1 (7.1) | 13 (92.9) |
| Clear on when and how AI-generated content may be used in clinical documentation | Baseline | 10 (55.6) | 6 (33.3) | 2 (11.1) |
| | Postintervention | 3 (21.4) | 4 (28.6) | 7 (50.0) |
| Have sufficient institutional guidance to use AI safely and appropriately | Baseline | 11 (61.1) | 6 (33.3) | 1 (5.6) |
| | Postintervention | 4 (28.6) | 2 (14.3) | 8 (57.1) |

*Note.* Baseline $n = 18$ and postintervention $n = 14$. Responses were grouped into the three categories shown. Responses were anonymous and unlinked.
